# Exposure to outdoor fine particulate matter (PM_2.5_) and blood lead level among children in Bangladesh

**DOI:** 10.64898/2026.12.22.26371300

**Authors:** Abdullah Al Nayeem, Sonjib Chakraborty

## Abstract

**Background:** Childhood lead exposure and outdoor fine particulate matter (PM_2.5_) pollution are major environmental health concerns in Bangladesh. We examined the association between estimated lifetime PM_2.5_ exposure and blood lead levels (BLLs) among young children.

**Methods:** We analyzed 10,131 children aged 12-59 months from the 2025 Bangladesh Multiple Indicator Cluster Survey (MICS). We linked venous blood lead measurements with child specific estimates of lifetime average outdoor PM_2.5_ exposure derived from monthly satellite data. We fitted survey-weighted multivariable linear regression models with log-transformed BLL adjusted for individual, socioeconomic, geographical, household and lead sources characteristics. We also examined the exposure-response relationship and effect modification across subgroups.

**Results:** Mean BLL was 5.2 µg/dL, and PM_2.5_ exposure ranged from 27.4 to 96.0 µg/m^3^. In the fully adjusted model, each 10 µg/m^3^ higher lifetime average PM_2.5_ exposure was associated with a 3.5% higher BLL (95% CI: 0.3, 6.7; p = 0.032). The estimate reduced substantially after adjustment for geographical variables including urban-rural residence and country districts. Children in the highest exposure tertile had an estimated 6.5% higher BLL (95% CI: -0.3, 13.8%) than those in the lowest tertile, although this association was not statistically significant. In sub-group analyses, associations were higher among older (48-59 months) and urban children, clean cooking fuel or piped water users, children not living near lead industry and whose mothers had no formal education. However, interaction tests did not support subgroup differences (all p ≥ 0.05). There was no evidence of non-linearity (p = 0.39).

**Conclusion:** Higher long-term ambient PM_2.5_ exposure was modestly associated with childhood BLLs, but the findings were sensitive to geographic and environmental adjustment. This national analysis highlights the need to study outdoor air pollution and lead exposure together. Direct measurements of airborne lead and shared pollution sources are needed to distinguish exposure pathways and guide prevention.

## 1. Introduction

Lead exposure during early life is associated with impaired cognitive and neurobehavioral development, including reduced intelligence and poorer academic performance[1]. Although blood lead levels (BLLs) have declined substantially in many high-income countries following the phase-out of leaded gasoline and reductions in lead-containing products, elevated exposure remains an important public health concern in many low- and middle-income countries (LMICs), including Bangladesh[2, 3]. Studies in Bangladesh have reported substantial childhood lead exposure, including elevated BLLs among children in both urban and rural settings[4–6]. These findings underscore the need to better characterize environmental pathways contributing to childhood lead exposure in Bangladesh.

Lead exposure in Bangladesh arises from multiple and potentially geographically heterogeneous sources. Reported sources include informal and substandard lead-acid battery recycling, industrial emissions, e-waste, lead-containing paints and cosmetics, contaminated food and spices, soil and household dust, and drinking water[7].This diversity of sources makes childhood lead exposure difficult to characterize using any single pathway. Airborne particulate pollution may represent one potentially important and understudied pathway of lead exposure, particularly in areas where combustion, industrial, traffic, waste, and battery-related activities contribute simultaneously to particulate and metal emissions[8].

Outdoor fine particulate matter (PM_2.5_; particles with an aerodynamic diameter ≤2.5 μm) can contain lead and be inhaled deep into the respiratory tract [9]. Evidence from Bangladesh demonstrates the presence of lead in PM_2.5,_ particularly in areas influenced by industrial and combustion-related activities [10, 11]. Recent measurements in Dhaka reported PM_2.5_-bound lead concentration of 177 ± 37.5 ng/m^3^ [12]. Several studies in Bangladesh have also characterized lead concentrations in PM_2.5_ and assessed their potential health risks[12, 13]. However, PM_2.5_ mass concentration is not a direct measure of lead exposure because the concentration and composition of particle-bound lead can vary across locations and emission sources [14].

Despite the substantial burden of childhood lead exposure and high outdoor PM_2.5_ levels in Bangladesh, the relationship between PM_2.5_ exposure and childhood blood lead levels (BLLs) remains poorly characterized. Existing evidence from Bangladesh has largely focused on specific lead sources, whereas evidence directly evaluating the relationship between ambient particulate pollution and childhood BLLs is limited. Evaluating this association while accounting for established lead sources may help clarify whether outdoor PM_2.5_ exposure is associated with childhood lead burden. We therefore investigated the association between lifetime average outdoor PM_2.5_ exposure and BLLs among children in Bangladesh while accounting for individual, socioeconomic, geographic, household, and local lead-source characteristics. We additionally examined potential nonlinear associations and effect modification by key child, household, and environmental characteristics.

## 2. Methods

### 2.1 Study design and participants

We conducted a cross-sectional analysis using data from the 2025 Bangladesh Multiple Indicator Cluster Survey (MICS), collected between February and June 2025. MICS is a nationally representative household survey assessing the health and well-being of women and children. Detailed survey methods have been described previously[15]. The survey was designed to provide estimates nationally, by urban and rural residence, and across eight administrative divisions, 64 districts, and three separately identified city-corporation domains. Households were selected using a two-stage cluster sampling design. First, census enumeration areas were selected with probability proportional to size. Second, 20 households were systematically selected within each sampled enumeration area. Overall, 3,149 clusters and 62,980 households were selected. Verbal informed consent was obtained from survey respondents.

For this analysis, we included children aged 12-59 months with valid blood lead measurements and linked geospatial exposure data. Of 17,132 children assessed for eligibility, 10,622 had valid blood lead measurements. We excluded children who had not lived in their current cluster since birth (n = 406) and those with missing model covariates (n = 85), yielding a final analytical sample of 10,131 children (Supplementary Fig. 1).

### 2.2 PM_2.5_ Assessment

Monthly satellite-derived surface PM_2.5_ concentrations (V6.GL.02) were obtained from the Atmospheric Composition Analysis Group at Washington University in St. Louis[16]. Concentrations were extracted at each survey cluster for January 2020 to December 2024. The primary exposure was each child’s estimated lifetime average PM_2.5_ concentration through December 2024, calculated by averaging monthly concentrations at the current residential cluster from the reported month and year of birth to December 2024. We selected this child-specific window to characterize sustained outdoor PM_2.5_ exposure during early childhood while avoiding the inclusion of prebirth periods for younger children. Restricting the analysis to children who had lived in their current location since birth helped support the assignment of historical exposure at that location.

Because PM_2.5_ estimates were unavailable for 2025, the primary exposure window did not include the months immediately preceding blood collection. We evaluated sensitivity to this incomplete coverage by extending exposure estimates through the interview month, substituting cluster-specific averages for the corresponding calendar months in 2020-2024 for unavailable months in 2025. This approach preserved the seasonal pattern of exposure but assumed that monthly concentrations in 2025 were similar to the 2020-2024 monthly climatology. We also calculated cluster-specific average PM_2.5_ concentrations over the fixed January 2020 to December 2024 period to assess whether findings depended on child-specific exposure windows rather than a common calendar period. The exposure estimates were highly correlated (Pearson’s r = 0.93 to 0.99; Supplementary Fig. 2). PM_2.5_ was modelled continuously per 10 µg/m^3^ higher concentration and categorically using survey-weighted tertiles of the primary exposure.

### 2.3 Blood lead level assessment

The primary outcome was BLL (µg/dL), among children aged 12 to 59 months. As part of the Bangladesh MICS 2025 biomarker component, approximately 2 mL of venous blood was collected from each participating child by trained personnel using aseptic procedures and disposable sterile syringes and needles. We excluded non-positive measurements and codes indicating missing or invalid results. BLL was natural log-transformed for regression analyses. The survey protocol was approved by the icddr,b ethical review committee in November 2024 (PR-24113). Written informed consent was obtained from a parent or guardian before blood collection, and procedures were implemented to protect participant confidentiality.

### 2.4 Potential Confounders

We selected potential confounders using a directed acyclic graph (DAG) and subject-matter expertise, given the limited availability of comparable global studies (S. Figure 3). Individual and socioeconomic characteristics included child age (months), sex, maternal education and MICS household wealth quintile. Child age was included because cumulative exposure increases with age and BLL generally rises during early childhood as mobility and hand-to-mouth activity increase. Maternal education and household wealth capture socioeconomic position, which may influence residential PM_2.5_ exposure, housing conditions, diet, and awareness of lead hazards. Geographic characteristics included urban/rural residence and the 67 MICS district/city domains, which capture differences in outdoor PM_2.5_ exposure, regional lead sources, and infrastructure. Household environmental characteristics included primary cooking fuel (clean vs dirty) and drinking-water source (tube well, piped, or other/surface water). Cooking fuel reflects household contributions to particulate exposure, while water sources may reflect infrastructure and potential lead exposure from contaminated pipes or fittings. We also adjusted for proximity to the lead-battery industry, defined as a facility near the child’s home that manufactures, recycles, or repairs vehicle batteries, or regular contact with a household member working in battery manufacturing.

### 2.5 Primary analysis

We accounted for the complex survey design using MICS cluster, stratum identifiers and survey weights. Participant characteristics were summarized across tertiles of lifetime average PM_2.5_ and compared using design-based Kruskal-Wallis tests for continuous variables and Rao-Scott adjusted χ^2^ tests for categorical variables. We used survey-weighted linear regression to examine the association between lifetime average PM_2.5_ and natural log-transformed blood lead concentrations. Regression coefficients were back-transformed and reported as the percentage change in geometric mean blood lead per 10 μg/m^3^ increase in lifetime average PM_2.5_. Four sequentially adjusted models were fitted: Model 1 included individual and socioeconomic characteristics, with child age modelled using a natural cubic spline (3 degrees of freedom; interior knots at 30 and 44 months; boundary knots at 12 and 59 months), and interview month; Model 2 additionally included residence and fixed effects for the 67 MICS district/city domains; Model 3 further adjusted for household characteristics; and Model 4 additionally included local lead sources. Model 4 was the primary fully adjusted model. Each of the models was fitted with PM_2.5_ as a continuous variable and with PM_2.5_ tertiles (T2 and T3 compared with T1). We further examined departures from linearity using a natural cubic spline in the fully adjusted model, comparing linear and nonlinear PM_2.5_ terms with design-based Wald tests, with interior knots at the 20^th^, 40^th^, 60^th^, and 80^th^ percentiles (52.7, 60.1, 65.6, and 71.4 μg/m^3^). We assessed effect modification by maternal education, child age group, wealth quintile, residence, clean cooking fuel, lead-battery industry, and drinking-water source. Subgroup-specific associations were derived as contrasts from the same fully adjusted interaction model used for the corresponding interaction test; the age spline was retained in the age-group analysis. Interaction was evaluated using design-based Wald tests of the PM_2.5_ * modifier product terms in the full sample. Overall, missing data were minimal (0.8%), and complete-case analyses were performed. All tests were two-sided with α = 0.05. Analyses were conducted in R 4.4.1 using the survey (4.5), lme4 (1.1-37), splines, gtsummary (2.5.1), and ggplot2 (4.0.3) packages.

### 2.6 Sensitivity analysis

We conducted sensitivity analyses to evaluate the robustness of the findings to alternative exposure definitions, correlation structures, geographic heterogeneity, and influential outcome values. We repeated the primary analysis using a chronic PM_2.5_ average for 2020 to 2024 and a lifetime average extended to the interview year using imputed 2025 exposure, to assess whether associations depended on the exposure window. We also used an unweighted domain/cluster random-intercept model replacing domain fixed effects to assess sensitivity to the assumed correlation structure. We repeated analyses after excluding the Dhaka and Sylhet divisions to assess geographic influence and the upper 1% of blood lead concentrations to assess the influence of extreme outcome values. Finally, we further checked our results adjusting for pica behaviour.

## 3. Results

### 3.1 Study participants characteristics

A total of 10,131 children aged 12-59 months were included in the analysis. The overall mean BLL was 5.2 μg/dL (SD 3.8). BLL distributions differed across tertiles (p < 0.001), with the highest mean in the highest exposure tertile (Table 1). Maternal education, household wealth, residence, administrative division, clean cooking stove use, drinking water source, and proximity to lead industry also differed across exposure tertiles (all p ≤ 0.005). Compared with children in the lowest PM_2.5_ exposure tertile, those in the highest tertile more frequently lived in urban areas (37.7% vs. 24.1%), belonged to the richest household wealth quintile (26.0% vs. 11.6%), used clean cooking stoves (38.9% vs. 11.9%), and used piped drinking water (36.6% vs. 15.6%). They also more frequently lived near lead industry (29.4% vs. 14.7%). Geographic differences were particularly pronounced: 55.7% of children in the highest exposure tertile lived in Dhaka Division, compared with 1.5% in the lowest tertile. Child age group differed across tertiles (p < 0.001), whereas there was no evidence of a difference in sex (p = 0.5).

**Table 1.** Characteristics of children aged 12-59 months by tertile of lifetime average PM_2.5_ exposure in Bangladesh.

|  |  | PM<sub>2.5</sub> tertile |  |  |  |
| Characteristics | Overall<br>N = 10131<sup>1</sup> | Tertile 1<br>N = 3993<sup>1</sup> | Tertile 2<br>N = 3448<sup>1</sup> | Tertile 3<br>N = 2690<sup>1</sup> | p-value<sup>*2*</sup> |
|---|---|---|---|---|---|
| **Blood lead, µg/dL** | 5.2 (3.8) | 4.6 (3.3) | 4.4 (2.7) | 6.4 (4.6) | <0.001 |
| **Maternal education** |  |  |  |  | 0.005 |
| None | 635 (6.3%) | 295 (6.9%) | 208 (6.8%) | 132 (5.2%) |  |
| Primary | 1,944 (19.5%) | 828 (21.4%) | 638 (18.8%) | 478 (18.4%) |  |
| Secondary | 6,723 (65.8%) | 2,576 (64.3%) | 2,317 (66.3%) | 1,830 (66.9%) |  |
| Higher | 829 (8.3%) | 294 (7.4%) | 285 (8.1%) | 250 (9.4%) |  |
| **Child age group** |  |  |  |  | <0.001 |
| 12-23 | 1,955 (19.3%) | 963 (24.0%) | 499 (15.1%) | 493 (18.8%) |  |
| 24-35 | 2,631 (26.4%) | 1,095 (28.6%) | 844 (25.8%) | 692 (24.8%) |  |
| 36-47 | 2,785 (26.8%) | 1,092 (26.4%) | 1,040 (29.3%) | 653 (24.5%) |  |
| 48-59 | 2,760 (27.6%) | 843 (21.0%) | 1,065 (29.8%) | 852 (31.9%) |  |
| **Child Sex** |  |  |  |  | 0.5 |
| Male | 5,311 (52.7%) | 2,075 (52.6%) | 1,825 (53.6%) | 1,411 (51.8%) |  |
| Female | 4,820 (47.3%) | 1,918 (47.4%) | 1,623 (46.4%) | 1,279 (48.2%) |  |
| **Wealth** |  |  |  |  | <0.001 |
| Poorest | 2,697 (22.4%) | 1,255 (28.8%) | 968 (25.8%) | 474 (12.7%) |  |
| Second | 2,407 (21.9%) | 942 (23.3%) | 909 (25.9%) | 556 (16.5%) |  |
| Middle | 2,057 (20.2%) | 789 (19.7%) | 702 (21.5%) | 566 (19.5%) |  |
| Fourth | 1,760 (19.4%) | 624 (16.5%) | 553 (16.4%) | 583 (25.3%) |  |
| Richest | 1,210 (16.0%) | 383 (11.6%) | 316 (10.5%) | 511 (26.0%) |  |
| **Residence** |  |  |  |  | <0.001 |
| Urban | 2,475 (28.4%) | 951 (24.1%) | 734 (23.5%) | 790 (37.7%) |  |
| Rural | 7,656 (71.6%) | 3,042 (75.9%) | 2,714 (76.5%) | 1,900 (62.3%) |  |
| **Division** |  |  |  |  | <0.001 |
| Barishal | 1,022 (5.1%) | 133 (1.9%) | 658 (9.3%) | 231 (4.1%) |  |
| Chattogram | 2,039 (23.3%) | 928 (21.7%) | 554 (22.5%) | 557 (25.7%) |  |
| Dhaka | 1,608 (22.8%) | 33 (1.5%) | 275 (11.3%) | 1,300 (55.7%) |  |
| Khulna | 1,578 (10.7%) | 599 (12.4%) | 584 (13.1%) | 395 (6.6%) |  |
| Mymensingh | 629 (8.3%) | 434 (16.1%) | 180 (7.7%) | 15 (1.0%) |  |
| Rajshahi | 1,123 (11.8%) | 398 (10.4%) | 586 (19.8%) | 139 (5.1%) |  |
| Rangpur | 1,465 (11.4%) | 802 (16.1%) | 610 (16.3%) | 53 (1.7%) |  |
| Sylhet | 667 (6.6%) | 666 (19.7%) | 1 (0.0%) | 0 (0.0%) |  |
| **Clean cooking stove** |  |  |  |  | <0.001 |
| No | 8,608 (78.5%) | 3,577 (88.1%) | 3,068 (86.4%) | 1,963 (61.1%) |  |
| Yes | 1,523 (21.5%) | 416 (11.9%) | 380 (13.6%) | 727 (38.9%) |  |
| **Drinking water source** |  |  |  |  | <0.001 |
| Tubewell | 8,142 (75.5%) | 3,263 (81.9%) | 2,933 (83.6%) | 1,946 (60.9%) |  |
| Piped | 1,678 (22.1%) | 591 (15.6%) | 414 (14.2%) | 673 (36.6%) |  |
| Other/surface | 311 (2.4%) | 139 (2.6%) | 101 (2.2%) | 71 (2.5%) |  |
| **Near lead industry** |  |  |  |  | <0.001 |
| No | 8,190 (79.6%) | 3,410 (85.3%) | 2,824 (83.0%) | 1,956 (70.6%) |  |
| Yes | 1,941 (20.4%) | 583 (14.7%) | 624 (17.0%) | 734 (29.4%) |  |

<sup>1</sup>Mean (SD); n (%)
<sup>2</sup>Design-based Kruskal-Wallis test; Pearson’s χ<sup>2</sup>: Rao & Scott adjustment
Tertile 1: 27.4-59.9 µg/m<sup>3</sup>; Tertile 2: >59.9-69.2 µg/m<sup>3</sup>; Tertile 3: >69.2-96.0 µg/m<sup>3</sup>

### 3.2 PM_2.5_ exposure and BLLs

Higher lifetime average PM_2.5_ exposure was associated with higher BLLs across all four models (Table 2). In Model 1, adjusted for nonlinear child age, sex, maternal education, household wealth quintile, and interview month, each 10 µg/m^3^ higher PM_2.5_ exposure was associated with a 10.8% higher BLL (95% CI: 9.2, 12.4%). This estimate decreased to 4.1% after additional adjustment for residence and the 67 MICS district/city domains and to 3.5% after further adjustment for cooking fuel and drinking water sources. Additional adjustment for proximity to lead-battery industry produced little further change. In the fully adjusted model, each 10 µg/m^3^ higher PM_2.5_ exposure was associated with a 3.5% higher BLL (95% CI: 0.3, 6.7%; p = 0.032).

**Table 2:** Associations of lifetime average PM_2.5_ exposure with percentage differences in BLL among children aged 12-59 months.

| Models | Continuous % change Per 10 µg/m<sup>3</sup> (95% CI) |  | Tertile (% change) |  |  |  |
|  |  | P | Tertile 1 | Tertile 2 | Tertile 3 | P for trend |
|---|---|---|---|---|---|---|
| Model 1 | 10.8 (9.2, 12.4) | <0.001 | Ref | 1.3 (-2.0, 4.8) | 35.1 (30.1, 40.4) | <0.001 |
| Model 2 | 4.1 (0.8, 7.4) | 0.015 | Ref. | 3.6 (-0.9, 8.3) | 7.1 (0.1, 14.6 | 0.047 |
| Model 3 | 3.5 (0.3, 6.7) | 0.031 | Ref. | 3.2 (-1.1, 7.8) | 6.5 (-0.3, 13.8) | 0.061 |
| Model 4 | 3.5 (0.3, 6.7) | 0.032 | Ref. | 3.3 (-1.1, 7.9) | 6.5 (-0.3, 13.8) | 0.061 |

Model 1 adjusted for: nonlinear child age (3-df natural cubic spline), interview month, sex, maternal education, wealth quintile; Model 2 adjusted for Model 1 variables + residence (urban/rural), 67 MICS district/city domains; Model 3 adjusted for Model 2 + clean cooking fuel, drinking water source; Model 4 adjusted for Model 3 + lead-battery industry.

In the fully adjusted categorical model, children in the middle and highest PM_2.5_ exposure tertiles had estimated 3.3% (95% CI: -1.1, 7.9%) and 6.5% (95% CI: -0.3, 13.8%) higher BLLs, respectively, than children in the lowest tertile. However, the estimate was not significant. The largest attenuation occurred after adjustment for residence and the 67 MICS district/city domains.

### 3.3 Exposure-concentration relationship

The exposure-concentration curve suggested a modest increase in adjusted geometric mean BLL at higher lifetime average PM_2.5_ concentrations (Fig. 1). The flexible curve was relatively flat below approximately 60 µg/m^3^ and increased thereafter, with wider uncertainty at the exposure extremes. There was no clear evidence of departure from linearity (p = 0.394); the overall flexible-spline association was also inconclusive (p = 0.164).

**Fig. 1:**
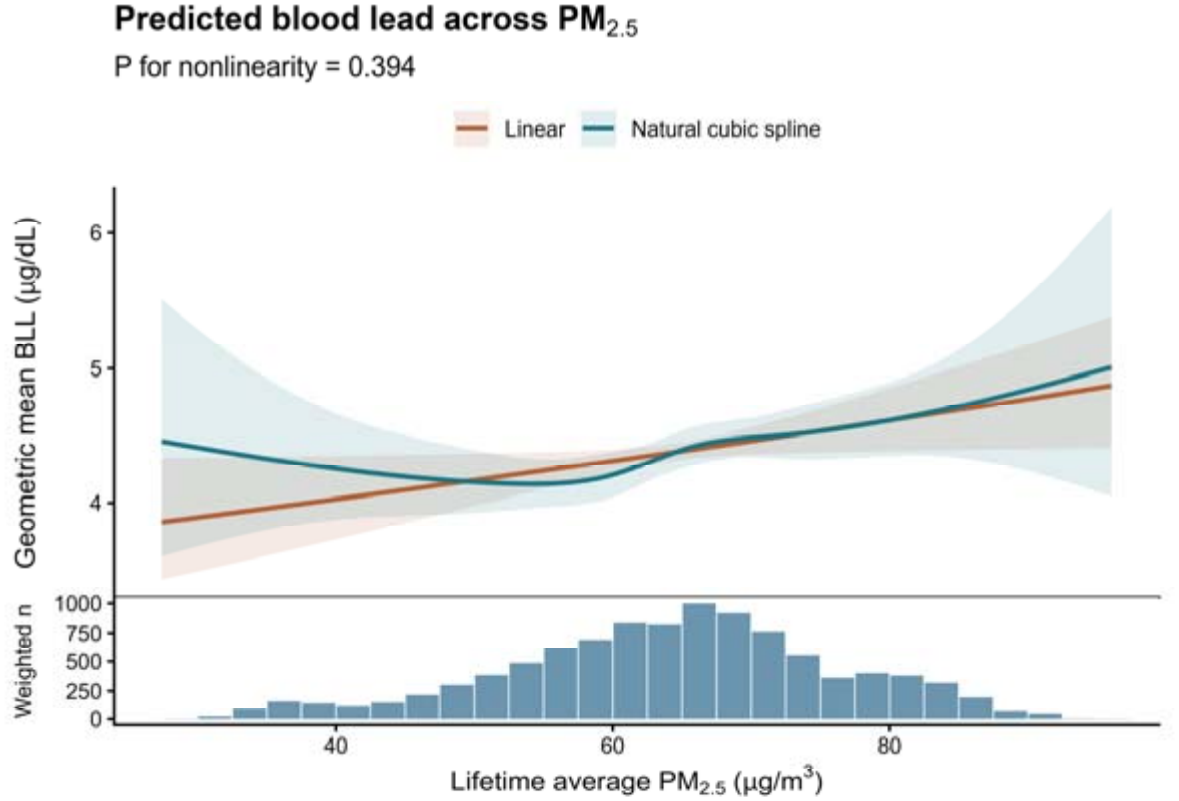
Exposure-concentration relationship between lifetime average PM_2.5_ exposure and blood lead levels among children aged 12-59 months in Bangladesh. The two solid lines represent the linear and natural cubic spline models, with distinct colours and corresponding shaded 95% confidence bands. Predictions are standardized geometric mean blood lead levels using model 4. The histogram shows the weighted distribution of PM_2.5_ exposure.

### 3.4 Sub-group analyses

Positive estimated associations between lifetime average PM□.□ exposure and BLLs were observed across all examined subgroups (Fig. 2), although several confidence intervals included zero. There was no clear evidence of effect modification by maternal education, child age group, household wealth quintile, residence, clean cooking fuel use, proximity to lead industry, or drinking water source (all p for interaction ≥ 0.05). Across maternal education categories, the estimated percentage difference in BLL per 10 µg/m^3^ higher PM_2.5_ ranged from 2.8% (95% CI: -1.4, 7.2) among children whose mothers had higher education to 5.4% (95% CI: 0.6, 10.4) among those whose mothers had no formal education. Across age groups, estimates ranged from 2.6% (95% CI: -1.1, 6.6) among children aged 36-47 months to 4.7% (95% CI: 0.9, 8.7) among those aged 48-59 months. The estimated association was numerically larger among urban children (4.9%; 95% CI: 0.9, 9.1) than rural children (2.9%; 95% CI: −0.3, 6.2). Estimates were 4.8% (95% CI: 0.6, 9.1) among children in households using clean cooking fuel and 3.1% (95% CI: −0.1, 6.3) among those not using clean fuel. Among children living near lead industry, the estimate was 2.6% (95% CI: −1.2, 6.6), compared with 3.7% (95% CI: 0.4, 7.0) among those not living near lead industry. Estimates by drinking water source ranged from 2.6% (95% CI: −2.9, 8.3) among users of other or surface water to 5.0% (95% CI: 0.6, 9.7) among piped-water users.

**Fig. 2:**
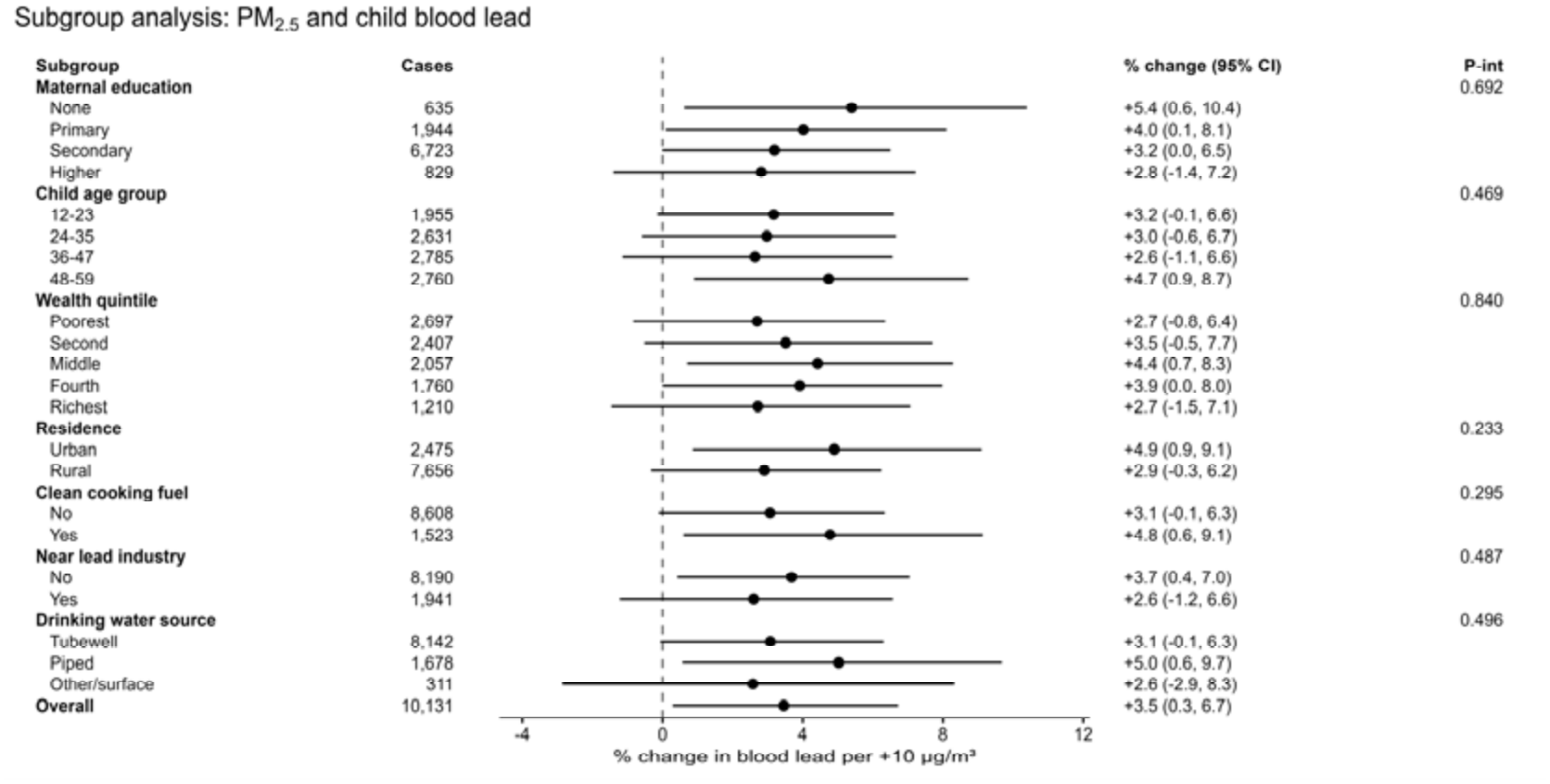
Subgroup-specific associations between lifetime average PM_2.5_ exposure and blood lead levels among children aged 12-59 months in Bangladesh.

**Fig. 3:**
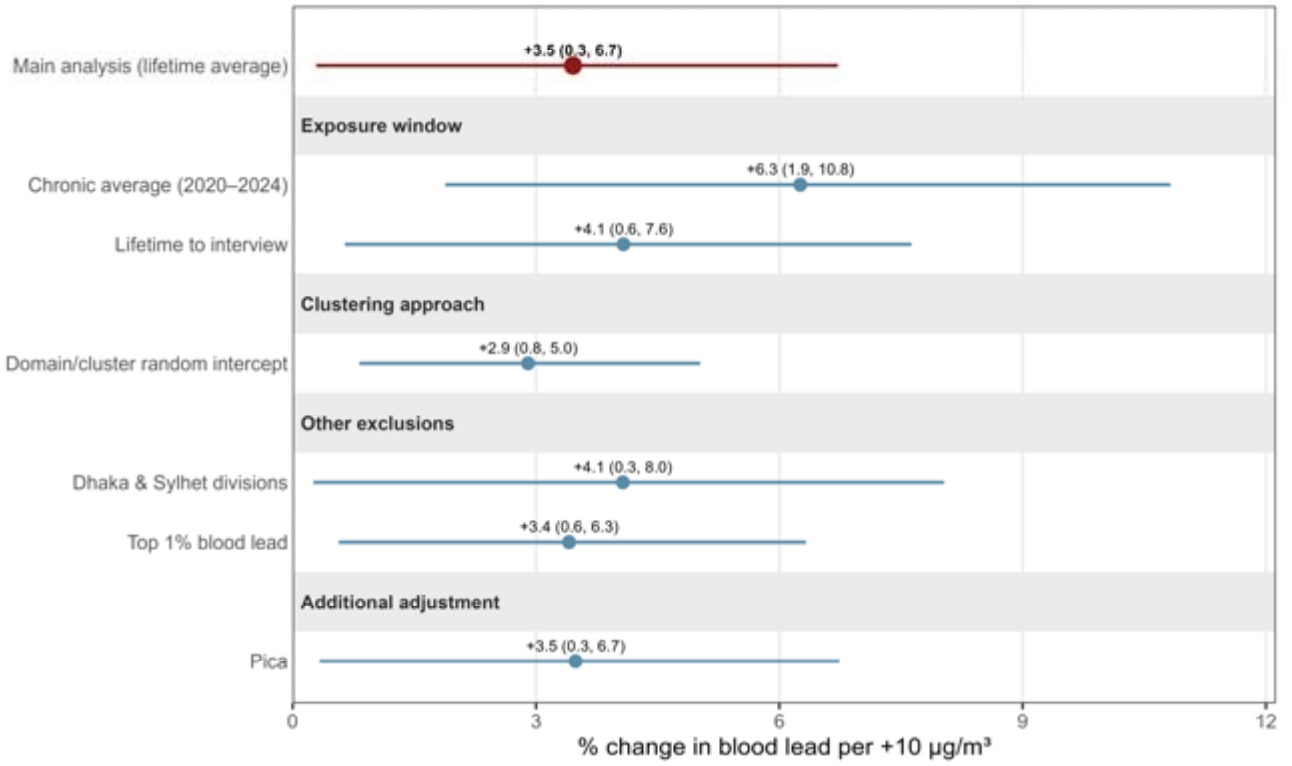
Selected sensitivity analyses of the association between lifetime average PM_2.5_ exposure and blood lead levels among children aged 12-59 months in Bangladesh.

### 3.5 Sensitivity Analyses

We conducted multiple sensitivity analyses to check the robustness of our main model findings (Fig. 3). Each 10 µg/m^3^ higher PM_2.5_ exposure was associated with a 6.3% higher BLL (95% CI: 1.9, 10.8) using the 2020-2024 average and a 4.1% higher BLL (95% CI: 0.6, 7.6) using lifetime exposure extended to interview with imputed 2025 concentrations. The unweighted domain/cluster random-intercept model, which replaced domain fixed effects, yielded an estimate of 2.9% (95% CI: 0.8, 5.0). Excluding the Dhaka and Sylhet divisions or the highest 1% of BLLs yielded estimates of 4.1% (95% CI: 0.3, 8.0) and 3.4% (95% CI: 0.6, 6.3), respectively. Additional adjustment for pica produced an estimate of 3.5% (95% CI: 0.3, 6.7).

## 4. Discussion

In this cross-sectional study, higher estimated lifetime average outdoor PM_2.5_ exposure was associated with modestly higher BLLs. The estimate reduced substantially after adjustment for urban-rural residence and district/city domains, indicating that geographic context accounted for an important part of the initial association. Although estimates from the categorical models were positive, their confidence intervals included zero. There was also no clear evidence of departure from linearity or effect modification across the examined subgroups. Evidence directly comparable to our study remains limited, but previous studies provide relevant context. In a cross-sectional study of 23,732 children attending health examinations in Beijing, Wu et al. (2025) reported a nonlinear association between acute ambient PM_2.5_ exposure and BLLs[17]. Their study examined short-term exposure using monitoring-station measurements. Differences in exposure windows, population characteristics, pollution composition, and covariate adjustment may contribute to the different exposure-response patterns. In Bangladesh, Woo et al. (2018) examined the relationship between childhood BLLs and residential airborne lead concentrations estimated using inverse-distance weighting in Munshiganj, Bangladesh[18]. Despite detecting elevated airborne lead, they found no statistically significant association with BLLs among 385 children. Their exposure measure represented lead in total suspended particles rather than total PM_2.5_ mass.

Geographic context and differences in environmental lead sources may contribute to variation in findings across studies. In our analysis, the estimated percentage difference in BLL per 10 µg/m^3^ higher PM_2.5_ decreased from 10.8% to 4.1% after additional adjustment for urban-rural residence and district/city domains. This attenuation suggests that the initial association partly reflected broad geographic differences related to both particulate pollution and lead exposure. Potential contributors include industrial activity, housing conditions, infrastructure, and dietary lead sources[7]. If these exposures also vary with residential PM_2.5_ concentrations, they could contribute to residual confounding.

The subgroup findings provide limited evidence for identifying exposure sources. Although the estimated PM_2.5_ and BLL association was numerically larger among urban children and piped-water users, interaction tests did not support differences by residence or drinking water source. Estimates were also numerically smaller among children with reported battery-related exposure, but there was no evidence of effect modification. These findings do not establish stronger associations in particular groups or exclude the importance of battery-related and waterborne lead exposure. Similarly, the small change after adjustment for the battery-related indicator does not rule out contributions from industrial sources that were incompletely captured.

Several exposure routes could coexist within these settings. Lead-containing airborne particles may contribute through inhalation, while deposition onto soil and household dust may create opportunities for ingestion through hand-to-mouth activities[19]. Shared industrial or waste-related sources may contaminate several environmental media simultaneously. Importantly, our exposure estimates represented total PM_2.5_ mass rather than particle-bound lead concentrations. The observed association may therefore reflect a combination of airborne lead exposure and other correlated sources.

These findings highlight the value of investigating air pollution and childhood lead exposure together. WHO recognizes that there is no known safe blood lead concentration, underscoring the importance of preventing exposure even at relatively low levels[20]. In Bangladesh, linking air-quality monitoring with lead-specific environmental surveillance and population biomonitoring could help identify shared pollution sources and inform targeted prevention. Such investigations should consider airborne particles alongside contaminated food and spices, household dust, soil, water, and occupational sources. Source-specific prevention efforts in Bangladesh demonstrate the value of this approach. Forsyth et al. (2023) reported reductions in turmeric contamination and BLLs among a small group of mill workers following an intervention combining public communication, stakeholder engagement, testing, and regulatory enforcement[21]. This example illustrates how identifying a particular lead source can inform practical action. Our findings support further investigation of potentially shared sources of particulate pollution and lead exposure, but do not establish that reducing total PM_2.5_ concentrations alone would lower childhood BLLs.

Overall, this study draws on a large sample of young children from a nationally representative survey and combines venous BLL measurements with child-specific estimates of outdoor PM_2.5_ exposure. Accounting for the complex sampling design and adjusting for socioeconomic, household, geographic, and battery-related characteristics further strengthened the analysis. However, as we assessed total PM_2.5_ mass without measuring its lead content, we could not identify specific lead sources or distinguish inhalation from other exposure routes. Assigning exposure at the cluster level may also have misclassified individual exposure. Furthermore, PM_2.5_ estimates ended in December 2024 and did not cover the months immediately preceding blood collection in 2025. Unmeasured lead exposure from contaminated food and spices, household dust, soil, and occupational sources may have contributed to residual confounding. The exclusion of children without valid blood measurements and those who had moved may also have affected generalizability. Despite these limitations, the study provides population-based evidence on the association between outdoor PM_2.5_ and childhood BLLs in Bangladesh and highlights the need to investigate shared pollution sources.

## AI assistance disclosure

The authors used Claude Opus 5.6 to assist with R coding. The first author manually reviewed all code, workflows, and functions. The authors also used GPT-6.1 Sol to check grammar and improve the flow of selected sentences. The author(s) reviewed and edited the output as needed and take full responsibility for the content of the published article.

## Acknowledgements

The authors thank the Bangladesh Bureau of Statistics (BBS) and UNICEF’s Multiple Indicator Cluster Surveys (MICS) programme for providing access to the Bangladesh MICS 2025 data.

## Data availability

The Bangladesh MICS 2025 data used in this study were obtained upon request from UNICEF’s MICS programme and cannot be shared directly by the authors. Interested researchers may request access through the https://mics.unicef.org/surveys, subject to the programme’s data access requirements.

## References

1. Lanphear BP, Hornung R, Khoury J, Yolton K, Baghurst P, Bellinger DC, et al. Low-Level Environmental Lead Exposure and Children’s Intellectual Function: An International Pooled Analysis. Environ Health Perspect. 2005;113:894–9. 10.1289/ehp.7688.

2. Ericson B, Hu H, Nash E, Ferraro G, Sinitsky J, Taylor MP. Blood lead levels in low-income and middle-income countries: a systematic review. Lancet Planet Health. 2021;5:e145–53. 10.1016/S2542-5196(20)30278-3.

3. Angrand RC, Collins G, Landrigan PJ, Thomas VM. Relation of blood lead levels and lead in gasoline: an updated systematic review. Environ Health. 2022;21:138. 10.1186/s12940-022-00936-x.

4. Mitra AK, Ahua E, Saha PK. Prevalence of and Risk Factors for Lead Poisoning in Young Children in Bangladesh. J Health Popul Nutr. 2012;30:404–9. 10.3329/jhpn.v30i4.13292.

5. Rony AR. Childhood Lead Exposure in Bangladesh: A Nationally Representative Biomonitoring Survey of Prevalence, Determinants, and Associations with Undernutrition and Anaemia. 2026. 10.2139/ssrn.7224044.

6. Kaiser R, Henderson AK, Daley WR, Naughton M, Khan MH, Rahman M, et al. Blood lead levels of primary school children in Dhaka, Bangladesh. Environ Health Perspect. 2001;109:563–6. 10.1289/ehp.01109563.

7. Majumder AK, Al Nayeem A, Islam M, Akter MM, Carter WS. Critical Review of Lead Pollution in Bangladesh. J Health Pollut. 2021;11:210902. 10.5696/2156-9614-11.31.210902.

8. Potter NA, Meltzer GY, Avenbuan ON, Raja A, Zelikoff JT. Particulate Matter and Associated Metals: A Link with Neurotoxicity and Mental Health. Atmosphere (Basel). 2021;12:425. 10.3390/atmos12040425.

9. Zeng X, Xu X, Zheng X, Reponen T, Chen A, Huo X. Heavy metals in PM2.5 and in blood, and children’s respiratory symptoms and asthma from an e-waste recycling area. Environmental Pollution. 2016;210:346–53. 10.1016/j.envpol.2016.01.025.

10. Majumder AK, Al Nayeem A, Islam M, Akter MM, Carter WS. Critical Review of Lead Pollution in Bangladesh. J Health Pollut. 2021;11:210902. 10.5696/2156-9614-11.31.210902.

11. Biswas SK, Tarafdar SA, Islam A, Khaliquzzaman M, Tervahattu H, Kupiainen K. Impact of unleaded gasoline introduction on the concentration of lead in the air of Dhaka, Bangladesh. J Air Waste Manag Assoc. 2003;53:1355–62. 10.1080/10473289.2003.10466299.

12. Rahat MMR, Rumman R, Ferdousi FK, Zhao S, Siddique MAB, Zhang G, et al. Heavy metals in atmospheric fine particulate matter (PM2.5) in Dhaka, Bangladesh: Source apportionment and associated health risks. Environmental Research. 2025;271:121071. 10.1016/j.envres.2025.121071.

13. Moniruzzaman M, Shaikh MAA, Saha B, Shahrukh S, Jawaa ZT, Khan MF. Seasonal changes and respiratory deposition flux of PM2.5 and PM10 bound metals in Dhaka, Bangladesh. Chemosphere. 2022;309:136794. 10.1016/j.chemosphere.2022.136794.

14. Jung C-C, Chou CC-K, Huang Y-T, Chang S-Y, Lee C-T, Lin C-Y, et al. Isotopic signatures and source apportionment of Pb in ambient PM2.5. Sci Rep. 2022;12:4343. 10.1038/s41598-022-08096-1.

15. Bangladesh Bureau of Statistics (BBS) and UNICEF Bangladesh. Bangladesh Multiple Indicator Cluster Survey 2025 | UNICEF Bangladesh. https://www.unicef.org/bangladesh/en/reports/bangladesh-multiple-indicator-cluster-survey-2025-0. Accessed 13 Dec 2026.

16. van Donkelaar A, Hammer MS, Bindle L, Brauer M, Brook JR, Garay MJ, et al. Monthly Global Estimates of Fine Particulate Matter and Their Uncertainty. Environ Sci Technol. 2021;55:15287–300. 10.1021/acs.est.1c05309.

17. Wu Y, Yang X, Wang H, Jia G, Cui L, Wang T. Impact of acute PM2.5 exposure on pediatric blood lead levels: evidence from Beijing, China. Human and Ecological Risk Assessment: An International Journal. 2025;31:53–68. 10.1080/10807039.2024.2428234.

18. Woo MK, Young ES, Mostofa MG, Afroz S, Sharif Ibne Hasan MO, Quamruzzaman Q, et al. Lead in Air in Bangladesh: Exposure in a Rural Community with Elevated Blood Lead Concentrations among Young Children. Int J Environ Res Public Health. 2018;15:1947. 10.3390/ijerph15091947.

19. Layton DW, Beamer PI. Migration of Contaminated Soil and Airborne Particulates to Indoor Dust. Environ Sci Technol. 2009;43:8199–205. 10.1021/es9003735.

20. WHO. Lead poisoning. https://www.who.int/news-room/fact-sheets/detail/lead-poisoning-and-health. Accessed 20 Dec 2026.

21. Forsyth JE, Baker M, Nurunnahar S, Islam S, Islam MS, Islam T, et al. Food safety policy enforcement and associated actions reduce lead chromate adulteration in turmeric across Bangladesh. Environ Res. 2023;232:116328. 10.1016/j.envres.2023.116328.

